# Impact of community Care (Education) and Treatment Reviews on secondary healthcare utilisation and costs among people with intellectual disability and autistic people: a matched cohort study

**DOI:** 10.64898/2026.12.02.26369503

**Authors:** Kang Wang, Huajie Jin, Peizhe Yan, Brónagh McCoy, Lauren Bell, Angela Hassiotis, André Strydom, Johnny Downs, Ben Carter, Robert Stewart, Afia Ali, Rory Sheehan

## Abstract

**Background:** Care (Education) and Treatment Reviews (C(E)TRs) were introduced in England to ensure that people with intellectual disability and autistic people at risk of psychiatric hospital admission receive the right care and support. However, little is known about their impact on secondary healthcare utilisation and costs.

**Aims:** To evaluate changes in secondary healthcare utilisation and costs following community C(E)TRs.

**Method:** A retrospective matched cohort study used linked mental healthcare and Hospital Episode Statistics records, including 493 community C(E)TR and 1,216 matched control observations between 2015 and 2024. Inverse probability weights targeting the average treatment effect on the treated (ATT) were estimated using logistic regression. Weighted difference-in-differences (DID) estimates used Poisson pseudo-maximum likelihood regression with observation-level bootstrap resampling.

**Results:** Prior psychotropic prescribing was more commonly recorded for C(E)TR observations than for controls. Weighting achieved balance across all included covariates. Model-adjusted six-month secondary healthcare costs decreased from £12,910 to £12,635 following community C(E)TRs and increased from £3,752 to £5,492 in controls. The additive DID was −£2,015 (95% CI −£6,761 to £2,880). Psychiatric inpatient costs had the largest negative DID point estimate, whereas the HES outpatient estimate was positive. The proportion of C(E)TR patients with a psychiatric admission was lower post-index than pre-index. Sensitivity analyses produced similar total-cost estimates.

**Conclusions:** We found no evidence that community C(E)TRs reduced total secondary healthcare costs over six months. However, lower post-index psychiatric admission proportions and service-specific cost estimates suggest possible changes in the setting or intensity of care.

## Introduction

Care (Education) and Treatment Reviews (C(E)TRs) are a nationally implemented mental health service intervention for people with intellectual disability and autistic people who are at risk of psychiatric hospital admission.^1,2^ Introduced in England in 2015 as part of the Transforming Care programme, community C(E)TRs are multidisciplinary reviews intended to prevent unnecessary admissions, facilitate access to community services, and improve continuity of care.^3–6^ Despite national implementation across England, evidence on their effects remains limited, consisting largely of descriptive reports, commentary and policy documents, with little patient-level evidence on subsequent healthcare utilisation.^7,8^ It remains unclear whether community C(E)TRs are associated with changes in healthcare use across different service settings and the resulting secondary healthcare costs. This study used linked electronic health records (EHRs) from the South London and Maudsley (SLaM) National Health Service (NHS) Foundation Trust and Hospital Episode Statistics (HES) to evaluate changes in secondary healthcare utilisation and cost following community C(E)TRs among people with intellectual disability and autistic people.^9–11^ The aims were to: (1) estimate changes in total secondary healthcare costs during the six months following a community C(E)TR compared with matched control observations; (2) examine changes across specific healthcare settings, including psychiatric inpatient, community mental health and general hospital services; and (3) explore cost estimates separately for the intellectual disability group and the autistic group without intellectual disability.

## Method

### Study design and data sources

A retrospective matched cohort study was conducted using linked EHR data from the SLaM NHS Foundation Trust and HES. SLaM is one of the largest providers of secondary mental healthcare in Europe, serving a diverse population of approximately 1.3 million residents in a geographic catchment comprising four South London boroughs. The Trust has used fully electronic clinical records since 2006. De-identified clinical data were accessed through the Clinical Record Interactive Search (CRIS) platform, which enables extraction of information from both structured fields and free-text records for research purposes.^9,10^

HES data were linked to SLaM records within a secure data environment and were used to capture activity in general hospital settings, including inpatient admissions, outpatient attendances, and accident and emergency (A&E) contacts. SLaM records were used to capture psychiatric inpatient admissions, community mental health contacts and home treatment team (HTT) activity. The study period covered 1 January 2015 to 31 December 2024, with linked HES data available up to 31 March 2024. Consequently, observations with index dates on or after 1 October 2023 may have incomplete six-month post-index HES follow-up. The full study protocol was published before data extraction.^12^ This study is reported in accordance with the Strengthening the Reporting of Observational Studies in Epidemiology (STROBE) statement. The completed cohort-study checklist is provided in Supplementary Table S1.^13^

### Study population and identification of community C(E)TRs

Eligible participants were patients of any age with a recorded diagnosis of intellectual disability (International Classification of Diseases, 10th Revision (ICD-10): F7x), autism (ICD-10: F84), or both, identified from structured diagnostic fields and natural language processing (NLP)-derived diagnostic records^14,15^. Participants were required to have received care from a SLaM community mental health service for at least one continuous year during the study period.

Community C(E)TRs were identified through keyword searches of structured and free-text clinical records using the terms “Care and Treatment Review”, “Care Education and Treatment Review”, “CTR”, and “CETR”.

Records identified by the search were manually reviewed to confirm community C(E)TRs and determine the meeting date. C(E)TRs occurring during psychiatric inpatient admissions were excluded.

The exposure group comprised patients who received a confirmed community C(E)TR, with the review date defined as the index date. Where a patient received multiple community C(E)TRs more than six months apart, each review was treated as a separate observation; reviews occurring within six months of an earlier review were not included separately. Accordingly, the unit of analysis was the C(E)TR observation rather than the individual patient, and a patient could contribute more than one observation.

Between one and five control observations without a recorded community C(E)TR were selected with replacement for each C(E)TR observation. Controls were matched on age (±3 years), sex, diagnostic group (intellectual disability with or without autism, or autism without intellectual disability) and duration of contact with SLaM services (±2 years). They were required to be under active community care and not admitted to a psychiatric inpatient service on the matched index date, and were assigned the same pseudo-index date as the corresponding C(E)TR observation.

### Outcomes and covariates

The primary outcome was the change in total secondary healthcare costs between the six months before and after the index date. Secondary outcomes were changes in service-specific healthcare costs across psychiatric inpatient care, home treatment team (HTT) activity, community mental health services, and HES-recorded general hospital care.

Baseline covariates included age, sex, ethnicity, deprivation score derived from the Index of Multiple Deprivation (IMD), diagnostic group, pre-existing psychiatric diagnoses, and recorded psychotropic prescribing history. Ethnicity was categorised as White, Black, Mixed, Asian, or Other. Pre-existing psychiatric diagnoses were categorised using ICD-10 diagnostic subchapters and included substance use, schizophrenia, mood disorders, anxiety disorders, eating or sleep disorders, personality disorders, and attention-deficit hyperactivity disorder (ADHD). Psychotropic medication variables included antipsychotics, antidepressants, mood stabilisers, hypnotics, and ADHD medication. Medication variables indicated whether a patient had ever been prescribed a medication within each class.

### Healthcare utilisation and costing

Healthcare utilisation data were obtained from both SLaM and HES records. Analyses included secondary healthcare utilisation across psychiatric inpatient, community mental health, and general hospital services. SLaM data were used to capture psychiatric inpatient care, HTT, and community mental health contacts, while HES data were used to identify general hospital inpatient admissions, outpatient visits, and A&E attendances.

Unit costs for psychiatric inpatient and community mental health services were derived from the NHS Cost Collection (NCC) and the Personal Social Services Research Unit (PSSRU) Unit Costs of Health and Social Care.^16,17^ Psychiatric inpatient stays were mapped to the corresponding service categories within the Mental Health Provider Spells (MHPS) section of the NCC, including adult acute, psychiatric intensive care, rehabilitation, forensic and other specialist services. Costs were calculated by multiplying the recorded length of stay by the corresponding unit cost per inpatient day. Community mental health contacts were similarly mapped to the relevant service categories within the Mental Health Care Contacts (MHCC) section of the NCC, including general psychiatry, forensic mental health, learning disability, psychotherapy, and other specialist community services, and costed using the corresponding unit cost per contact. Although HTT is classified within MHCC, HTT input often spans multiple days; therefore, costs were calculated based on the number of HTT days. Full details of the service categories, NCC codes, and unit costs are provided in Supplementary Table S2.

HES activity was grouped using Healthcare Resource Group (HRG) classifications and assigned the corresponding NHS unit costs, with inpatient stays costed per episode and outpatient and A&E visits costed per attendance. Costs were estimated from the NHS secondary healthcare provider perspective and expressed in 2023/24 UK pounds sterling (£). Total secondary healthcare costs were calculated separately for each observation during the six months pre-index and post-index periods. For each service component, the absence of recorded healthcare activity during an observed six-month period was interpreted as no use of that service, and utilisation and associated costs were therefore assigned a value of zero.

The direct operational cost of delivering a community C(E)TR was estimated separately at approximately £1,916 per review. This estimate was based on staff time required to prepare for and conduct a C(E)TR, including commissioner and panel member time and attendance by the multidisciplinary healthcare team, valued using PSSRU 2024 unit costs. The delivery cost was not included in the primary cost outcome because the analysis was designed to examine changes in downstream secondary healthcare expenditure following a community C(E)TR rather than the total cost of implementing the intervention.

### Statistical analysis

Baseline demographic and clinical characteristics were summarised for the full matched sample. Continuous variables were summarised using means and standard deviations or medians and interquartile ranges, and categorical variables using frequencies and percentages. Covariate balance was evaluated using standardised mean differences (SMDs).

Propensity scores were estimated using a main-effects logistic regression model aligned with the companion clinical analysis. Covariates were age, sex, ethnicity entered as separate categorical indicators including an unknown/not-recorded category, diagnostic group (intellectual disability and autism without intellectual disability), deprivation score, psychiatric diagnoses and psychotropic medication use. Inverse Probability of Treatment Weights (IPTW) targeting the average treatment effect on the treated (ATT) assigned a weight of 1 to C(E)TR observations and a weight of *e(X)/[1−e(X)]* to control observations, where *e(X)* was the estimated propensity score. Diagnostics included exposure-specific propensity score distributions, weight percentiles, effective sample size (ESS) and SMDs. Absolute SMDs below 0.10 were considered indicative of acceptable balance.

Costs were represented as paired pre-index and post-index observations. The primary weighted difference-in-differences (DID) model included exposure group, period and their interaction. Poisson pseudo-maximum likelihood (PPML) regression with a log link was used because it accommodates zero costs and estimates the conditional mean without requiring costs to follow a Poisson distribution. Robust standard errors were clustered at the observation level to account for paired pre-index and post-index costs. Fitted marginal mean costs were obtained for the four exposure-by-period cells, and the primary effect measure was the additive DID in pounds sterling. The DID interpretation assumes that, without community C(E)TR exposure, mean costs would have changed in parallel between groups.

Confidence intervals were estimated using 1000 observation-level non-parametric bootstrap samples, with the propensity model and ATT weights re-estimated within each replicate. Sensitivity analyses comprised a complete-case ethnicity analysis, a covariate-adjusted weighted PPML model and truncation of ATT weights at the 1st and 99th percentiles. As linked HES data were available only up to 31 March 2024, an additional sensitivity analysis restricted the sample to observations with index dates before 1 October 2023, ensuring complete six-month post-index HES follow-up. Service-component analyses used the primary ATT weights. Diagnostic-group analyses re-estimated propensity scores separately and were regarded as exploratory because of poorer subgroup balance after weighting. Component and subgroup analyses were not adjusted for multiple comparisons. Analyses were conducted in Stata/MP 17.

### Ethics approval

The CRIS system at SLaM has ethical approval for secondary analysis of de-identified records (Oxford Research Ethics Committee C, reference 23/SC/0257). The present study received local approval from the SLaM CRIS Oversight Committee (reference 2455/24-088). Individual informed consent was not required because the study involved secondary analysis of de-identified routinely collected clinical records under the CRIS ethical and governance approvals.

## Results

### Cohort and baseline characteristics

The matched cohort included 1,709 observations, comprising 493 community C(E)TR observations and 1,216 matched control observations (Fig. 1). Of these, 289 C(E)TR and 774 control observations were from patients with intellectual disability (with or without co-occurring autism), and 204 C(E)TR and 442 control observations were from autistic patients without intellectual disability.

**Fig 1.**
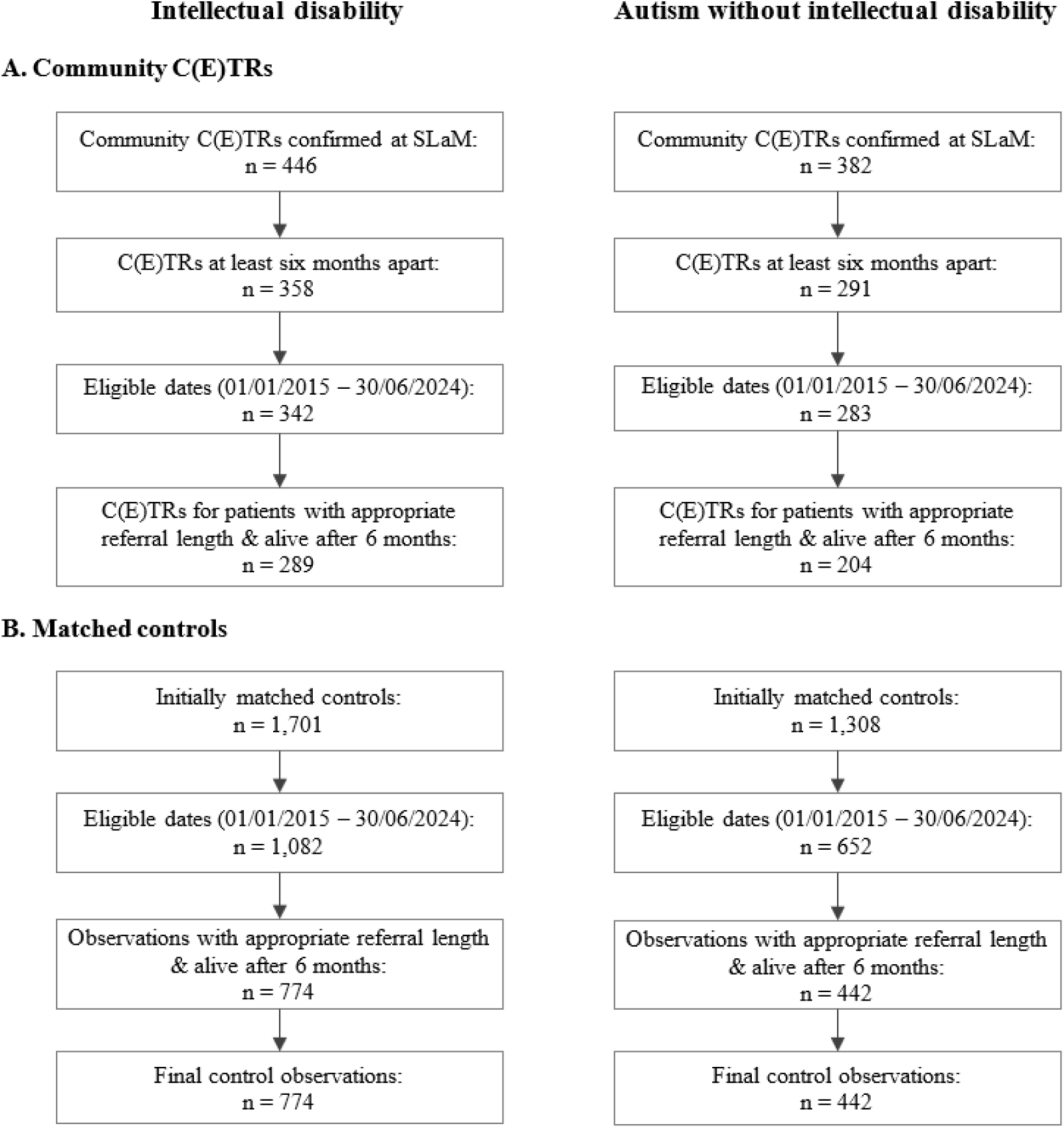
Selection of community C(E)TR and matched control observations for the economic analysis. The final observation-level cohort contained 493 community C(E)TR and 1,216 matched observations (1,709 observations in total). All were included in the primary propensity and cost analyses.

Baseline characteristics of each group are presented in Table 1. Within diagnostic groups, age and sex distributions were broadly similar between C(E)TR and control observations after matching. Among patients with intellectual disability, 35.3% of the C(E)TR observations and 34.1% of controls were female; median ages were 25.0 and 27.5 years, respectively. Among autistic patients, 53.9% of the C(E)TR group and 54.5% of the controls were female, and the median age was 16.0 years in both groups. However, a history of psychotropic prescribing was more common among C(E)TR observations than among controls. A prior antipsychotic use was recorded for 95.5% of C(E)TR observations compared with 74.4% of control observations in the intellectual disability group, and 84.8% compared with 31.4% in the autism without intellectual disability group. Similar patterns were observed for antidepressant, mood stabiliser, and hypnotic medication use.

**Table 1.** Baseline characteristics of the fully matched observation sample.

|  | **Intellectual disability** |  | **Autism without intellectual disability** |  |
| **Characteristic** | **C(E)TR (n=289)** | **Controls (n=774)** | **C(E)TR (n=204)** | **Controls (n=442)** |
|---|---|---|---|---|
| Sex (% female) | 35.3 | 34.1 | 53.9 | 54.5 |
| Age (years) |  |  |  |  |
| Median (IQR) | 25.0 (17, 32) | 27.5 (17, 35) | 16.0 (15, 17) | 16.0 (14,18) |
| Mean (SD) | 27.4 (13.0) | 29.4 (13.5) | 17.6 (8.1) | 18.4 (9.0) |
| Ethnicity (%) |  |  |  |  |
| White | 35.3 | 35.8 | 71.1 | 58.1 |
| Black | 46.0 | 45.0 | 10.8 | 13.6 |
| Mixed | 8.7 | 6.3 | 9.8 | 12.4 |
| Asian | 6.9 | 6.5 | 4.4 | 6.3 |
| Other | 0.7 | 3.0 | 1.5 | 2.5 |
| Deprivation score, mean (SD) | 28.9 (12.8) | 27.4 (10.1) | 19.3 (11.8) | 23.8 (10.5) |
| Psychiatric diagnoses (%) |  |  |  |  |
| Substance use | 2.1 | 9.6 | 2.5 | 2.7 |
| Schizophrenia | 29.8 | 39.3 | 8.3 | 7.5 |
| Mood disorders | 10.7 | 11.0 | 19.6 | 12.9 |
| Anxiety disorders | 19.0 | 14.3 | 40.7 | 26.5 |
| Eating/sleep disorder | 0.7 | 0.6 | 5.9 | 3.4 |
| Personality disorders | 10.0 | 7.8 | 5.4 | 2.5 |
| ADHD | 27.0 | 25.3 | 28.9 | 30.8 |
| Medication (%) |  |  |  |  |
| Antipsychotics | 95.5 | 74.4 | 84.8 | 31.4 |
| Antidepressants | 69.9 | 54.5 | 90.7 | 58.6 |
| Mood stabilisers | 64.4 | 42.1 | 28.9 | 12.0 |
| ADHD medication | 34.9 | 22.5 | 39.2 | 27.8 |
| Hypnotics | 91.0 | 76.4 | 78.9 | 45.9 |

Values describe observations rather than unique patients because an individual could contribute more than one observation when eligible reviews were more than six months apart. IQR, interquartile range; SD, standard deviation; ADHD, attention deficit hyperactivity disorder.

ATT inverse probability weighting improved covariate balance between exposure groups (Supplementary Table S3 and Supplementary Figs S1–S3). Propensity scores showed usable but incomplete overlap between groups. The effective sample size after weighting was 493.0 for C(E)TR observations and 413.8 for control observations. Weighting reduced the maximum absolute SMD from 0.802 before weighting to 0.071 after weighting, with all included covariates achieving an absolute SMD below 0.10.

### Total secondary healthcare costs

The primary PPML DID model included 3,418 person-period records from all 1,709 observations. Model-adjusted marginal mean costs are presented in Table 2.

**Table 2.** Model-adjusted mean secondary healthcare costs before and after community C(E)TR.

| **Cohort** | **Pre-index mean (£)** | **Post-index mean (£)** | **Within-group change (£)** | **DID (£; 95% CI)** |
|---|---|---|---|---|
| C(E)TR | 12,910 | 12,635 | -275 |  |
| Control | 3,752 | 5,492 | 1,741 |  |
| DID |  |  |  | -2,015 (-6,761 to 2,880) |

Means are marginal fitted values from the primary ATT-IPTW Poisson pseudo-maximum likelihood model with a log link using all 1,709 observations. The confidence interval is the observation-level bootstrap percentile interval from 994 estimable of 1000 requested replicates; propensity scores and weights were re-estimated in every replicate. DID, difference-in-differences; ATT, average treatment effect on the treated.

Among C(E)TR observations, model-adjusted mean six-month secondary healthcare costs decreased from £12,910 before the index date to £12,635 after the index date (within-group change: −£275, −2.1%). In contrast, costs among control observations increased from £3,752 to £5,492 (within-group change: £1,741, 46.4%). The resulting additive DID estimate was −£2,015 (95% bootstrap percentile CI −£6,761 to £2,880).

Although the point estimate indicated lower downstream secondary healthcare costs following community C(E)TR, the confidence interval was wide and included null. Sensitivity analyses produced similar estimates: −£1,924 for the complete-case ethnicity analysis, −£2,090 for the covariate-adjusted weighted PPML analysis, −£2,108 for the truncated-weight analysis, and −£2,921 for the analysis restricted to complete six-month HES follow-up (Supplementary Table S4).

### Changes in service-specific healthcare costs

Service-specific analyses indicated heterogeneous changes across healthcare settings rather than consistent reductions across all services (Table 3).

**Table 3.**
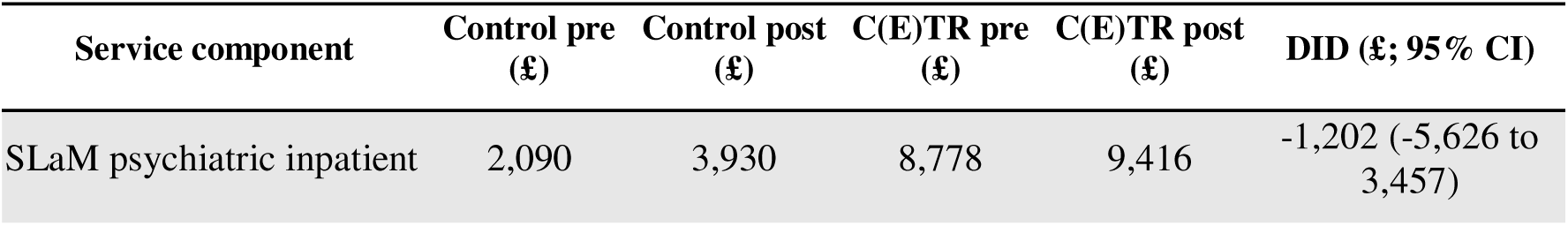
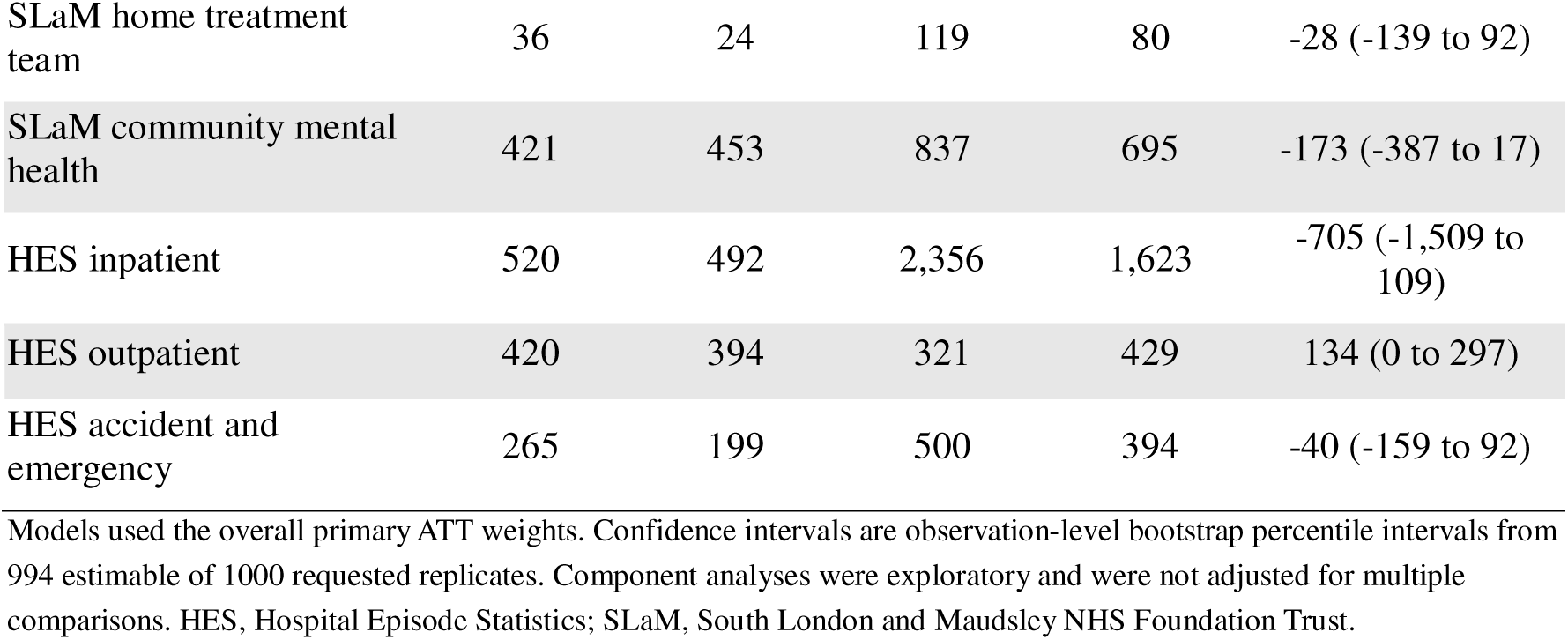
Adjusted secondary healthcare costs by service component before and after the index date.

The largest negative DID point estimate was observed in SLaM psychiatric inpatient costs (−£1,202; 95% CI −£5,626 to £3,457). Negative DID point estimates were also observed for HES inpatient costs (−£705; 95% CI −£1,509 to £109), SLaM community mental health costs (−£173; 95% CI −£387 to £17), accident and emergency costs (−£40; 95% CI −£159 to £92) and SLaM HTT costs (−£28; 95% CI −£139 to £92).

In contrast, the DID point estimate for HES outpatient costs was positive (£134; 95% CI £0 to £297). As component analyses were exploratory and not adjusted for multiple comparisons, the isolated outpatient estimate should be interpreted cautiously.

Overall, these findings suggest that community C(E)TRs were associated with changes in the distribution of secondary healthcare activity across service settings rather than uniform reductions in healthcare use.

### Psychiatric inpatient admission and resource intensity

As psychiatric inpatient care represented the largest component of secondary healthcare costs, further analyses examined changes in psychiatric admission occurrence and inpatient resource intensity (Table 4).

**Table 4.** Changes in psychiatric inpatient admission and resource intensity following community C(E)TR observations.

|  | **Pre-index** |  |  | **Post-index** |  |  | **Change in (post-pre)** |  |  |
|  | **No. of observations with ≥1 psychiatric admission, n (%)** | **Mean LoS** | **Mean daily inpatient cost** | **No. of observations with ≥1 psychiatric admission, n (%)** | **Mean LoS** | **Mean daily inpatient cost** | **Admission proportion** | **LoS** | **Cost** |
|---|---|---|---|---|---|---|---|---|---|
| Intellectual disability |  |  |  |  |  |  |  |  |  |
| C(E)TR (n=289) | 36 (12.5%) | 56.6 | £1,036 | 25 (8.7%) | 75.2 | £1,256 | -3.8 | 18.6 | £220 |
| Control (n=774) | 26 (3.4%) | 51.5 | £568 | 34 (4.4%) | 55.1 | £771 | 1.0 | 3.6 | £203 |
| Autism without intellectual disability |  |  |  |  |  |  |  |  |  |
| C(E)TR (n=204) | 27 (13.2%) | 62.3 | £1,319 | 19 (9.3%) | 71.8 | £1,668 | -3.9 | 9.5 | £349 |
| Control (n=442) | 13 (2.9%) | 50.2 | £947 | 12 (2.7%) | 62.4 | £1,211 | -0.2 | 12.2 | £264 |

LoS, length of stay (days).

The proportion of C(E)TR observations with at least one psychiatric inpatient admission was lower in the six-month post-index period than in the pre-index period. In the intellectual disability group, this proportion decreased from 12.5% in the six months before the index date to 8.7% in the six months after the index date, while it increased slightly from 3.4% to 4.4% among controls. In the autism without intellectual disability group, the proportion decreased from 13.2% to 9.3% in the C(E)TR group and remained similar among controls (2.9% to 2.7%).

Among patients who experienced a psychiatric inpatient admission, changes in inpatient resource intensity differed between diagnostic groups. In the intellectual disability group, mean length of stay increased by 18.6 days in the C(E)TR group, from 56.6 days pre-index to 75.2 days post-index, compared with an increase of 3.6 days among controls (51.5 to 55.1 days). Average daily inpatient costs increased in both groups, by £220 in the C(E)TR group (£1,036 to £1,256) and £203 among controls (£568 to £771). Among autistic patients without intellectual disability, mean length of stay increased by 9.5 days in the C(E)TR group (62.3 to 71.8 days) and by 12.2 days among controls (50.2 to 62.4 days). In contrast, the increase in average daily inpatient cost was greater in the C(E)TR group (£349; £1,319 to £1,668) than among controls (£264; £947 to £1,211).

These findings show that the lower post-index occurrence of psychiatric admission in the C(E)TR group was accompanied by longer mean lengths of stay and higher average daily inpatient costs among those who were admitted. The magnitude of these changes differed by diagnostic group, with a larger increase in length of stay relative to controls in the intellectual disability group and a larger increase in daily inpatient cost relative to controls in the autism without intellectual disability group.

### Diagnostic-group analyses

Exploratory analyses examined total secondary healthcare cost changes by diagnostic groups (Table 5). Among patients with intellectual disability, the DID estimate was −£708 (95% CI −£5,560 to £4,126). Among autistic patients without intellectual disability, the corresponding estimate was −£5,232 (95% CI −£14,651 to £3,827).

**Table 5.** Exploratory total-cost analyses by diagnostic group.

| **Diagnostic group** | **Control pre (£)** | **Control post (£)** | **C(E)TR pre (£)** | **C(E)TR post (£)** | **DID (£; 95% CI)** |
|---|---|---|---|---|---|
| Intellectual disability | 2,549 | 3,531 | 10,910 | 11,184 | -708 (-5,560 to 4,126) |
| Autism without intellectual disability | 4,864 | 9,043 | 15,745 | 14,692 | -5,232 (-14,651 to 3,827) |

Propensity scores were re-estimated separately within each diagnostic group and in every bootstrap replicate. For sparse-data stability, the subgroup propensity model combined Mixed and Other ethnicity; the intellectual-disability model also omitted eating/sleep disorder. Original ethnicity categories were retained for balance assessment. Maximum absolute weighted SMDs were 0.189 for intellectual disability (rare other ethnicity) and 0.111 for autism without intellectual disability (sex), so subgroup findings are exploratory. Percentile intervals used 997 and 981 estimable of 1000 requested replicates, respectively. Full-specification sensitivity DIDs were -£708 and -£5,232, respectively; bootstrap estimation was less stable because of sparse-category separation (736 and 932 estimable replicates). CI, confidence interval; SMD, standardised mean difference.

Residual covariate imbalance after subgroup-specific weighting was greater than in the overall analysis, with maximum absolute weighted SMDs of 0.189 for the intellectual disability group and 0.111 for the autism without intellectual disability group. Therefore, these subgroup estimates should be interpreted as exploratory rather than as evidence of differential effects.

## Discussion

This study evaluated changes in secondary healthcare utilisation and associated costs following community C(E)TRs using linked electronic health records from psychiatric and general hospital services. The primary analysis found no clear evidence of a change in total secondary healthcare costs following community C(E)TRs, with an additive DID estimate of −£2,015 and a confidence interval spanning both cost reductions and increases. Service-specific estimates varied across healthcare settings: psychiatric inpatient costs showed the largest negative DID point estimate, whereas the estimate for HES outpatient costs was positive. The proportion of C(E)TR observations with a psychiatric inpatient admission was lower in the post-index than in the pre-index period, while those who were admitted had longer mean lengths of stay and higher average daily inpatient costs. These findings suggest that changes following community C(E)TRs were not characterised by a uniform reduction in secondary healthcare expenditure, but by differing patterns across service settings.

The observed pattern is broadly consistent with the intended role of community C(E)TRs as multidisciplinary interventions designed to improve care coordination, identify unmet support needs, and reduce inappropriate reliance on psychiatric inpatient care. Although the present study cannot establish causal effects, the observed reduction in psychiatric admission occurrence following community C(E)TRs was consistent with the policy objective of supporting patients within community settings where appropriate. Nevertheless, the absence of a clear reduction in total secondary healthcare costs indicates that changes in one component of care may not translate directly into overall cost savings within a short observation period.

From a resource perspective, changes in the setting of care may alter the distribution of healthcare activity and costs across services without necessarily reducing aggregate expenditure. In this study, psychiatric inpatient costs showed the largest negative DID estimate, whereas HES outpatient costs showed a positive DID estimate, with smaller and more uncertain changes across other service components. This pattern may reflect differences in the setting and intensity of healthcare delivery rather than a simple reduction in healthcare need. More broadly, the Transforming Care programme recognised the need to strengthen community-based provision alongside reducing reliance on inpatient care, with resources expected to shift from hospital to community settings. Strengthening community-based provision may itself require sustained multidisciplinary input and proactive support for people with intellectual disability and autistic people experiencing mental health difficulties or behaviours that challenge. Reductions in inpatient use may therefore represent a potentially meaningful change in care delivery even when aggregate secondary healthcare expenditure is not reduced.

A further finding concerned the characteristics of psychiatric inpatient use among those who were admitted. The lower post-index occurrence of psychiatric admission among C(E)TR observations was accompanied by longer mean lengths of stay and higher average daily inpatient costs among those admitted, although the magnitude of these changes differed by diagnostic group. Previous service-level evidence provides some context for this finding, although it is not directly comparable. Jones and Woodrow (2023) found that, among patients admitted to two NHS assessment and treatment units, those who received a Care and Treatment Review (CTR) experienced longer admissions than those who did not, and suggested that CTRs may be more likely to be initiated where there are barriers to discharge.^18^ However, their study examined CTRs in an inpatient context, whereas our analysis assessed psychiatric admissions occurring before and after community C(E)TRs. One possible explanation for the pattern observed in our study is that some patients whose needs could be managed within community settings were less likely to require subsequent admission, whereas those who were admitted represented a subgroup with more complex or intensive support needs. This interpretation remains speculative because the characteristics of admissions that may otherwise have occurred cannot be directly observed. Differences in underlying clinical complexity, social circumstances, local service availability and community support may also have contributed. In addition, higher average daily inpatient costs may partly reflect differences in the types of inpatient services used, as unit costs varied across ward categories. These findings highlight that evaluating community interventions solely through admission rates or aggregate costs may overlook changes in the complexity and intensity of care among patients who continue to require inpatient services.

Evidence on community C(E)TRs remains limited, with previous work consisting largely of descriptive reports, policy evaluations, and small, service-level studies focused primarily on psychiatric inpatient outcomes.^18^ To our knowledge, this is the first study to compare secondary healthcare utilisation and associated costs between patients receiving community C(E)TRs and matched controls. By combining linked psychiatric and general hospital records within a matched longitudinal design, this study extends beyond psychiatric inpatient outcomes to examine costs across multiple secondary healthcare settings.

This study has several strengths. First, community C(E)TR were identified through a combination of searches of structured and free-text clinical records and manual validation, supporting accurate identification of eligible events. Second, the matched cohort design, combined with ATT inverse probability weighting, improved balance in measured baseline characteristics between C(E)TR and control observations, while the DID framework accounted for pre-index differences in healthcare costs between groups. Third, linkage of psychiatric and general hospital records enabled healthcare utilisation and costs to be examined longitudinally across multiple secondary healthcare settings. Finally, observation-level bootstrap resampling incorporated uncertainty arising from propensity score estimation and weighting, and the robustness of the primary findings was examined through a range of sensitivity analyses.

Several limitations should be considered when interpreting these findings. First, as this was an observational study using routinely collected clinical data, residual confounding cannot be excluded despite matching and propensity score weighting. Patients receiving community C(E)TRs demonstrated substantially greater baseline clinical complexity and healthcare utilisation than controls, and unmeasured differences in psychiatric severity or social support needs may have influenced outcomes. Second, mental healthcare utilisation was derived from a single NHS mental health trust. SLaM records may not capture mental healthcare received outside the Trust catchment during follow-up. Although HES provides wider national coverage for general hospital activity in England, it does not fully address potential loss of out-of-area mental health service use. The single-trust setting may also limit the generalisability of the findings, as the implementation of community C(E)TRs, availability of community-based support, inpatient service provision and patient populations may differ across regions. We assessed the feasibility of a parallel analysis using data from North London NHS Foundation Trust (NLFT), but the number of eligible C(E)TR observations was too small to support a reliable comparative analysis. The present findings therefore remain based on a single NHS mental health trust and may not generalise to other settings. In addition, HES data were available only up to 31 March 2024, resulting in incomplete post-index general hospital follow-up for some observations towards the end of the study period; however, restricting the analysis to observations with complete six-month HES follow-up produced a similar total-cost estimate. Larger multi-site studies are needed before the findings can be generalised across NHS settings and to estimate the national resource implications of community C(E)TRs.

Third, the analysis was limited to secondary healthcare utilisation and did not include primary care, social care, informal care, or education-related support. The absence of social care data is particularly important, as reviews may identify unmet support needs and recommend actions involving social care or local authority services. Changes in secondary healthcare expenditure therefore capture an important, but only part of the wider resource consequences of a C(E)TR. Finally, health-related quality-of-life data were also unavailable, so quality-adjusted life years (QALYs) could not be estimated, and the cost-effectiveness of community C(E)TRs could not be assessed. Therefore, this study is an analysis of secondary healthcare utilisation and costs but not a full economic evaluation. Future prospective evaluations incorporating clinical and health-related quality-of-life outcomes alongside primary care, social care and other relevant service utilisation would provide a more comprehensive assessment of the costs and consequences of community C(E)TRs. These findings support the need for the planned prospective cohort study, using a resource-use questionnaire to capture wider health, social care, education-related and community support inputs beyond secondary healthcare.

In conclusion, community C(E)TRs were associated with changes in secondary healthcare utilisation patterns among people with intellectual disability and autistic people receiving routine mental healthcare services. There was no clear evidence of a reduction in total secondary healthcare costs, although the point estimate was compatible with a potentially meaningful reduction. Psychiatric admission occurrence was lower in the post-index period among C(E)TR observations, while admissions that did occur were characterised by longer stays and higher average daily costs in some groups. These findings suggest that evaluating community C(E)TRs solely in terms of aggregate secondary healthcare expenditure may overlook changes in the setting and characteristics of care. Further evaluation incorporating clinical outcomes, health-related quality of life and resource use beyond secondary healthcare is needed to understand their broader costs and consequences.

## Data Availability

The individual-level data used in this study are not publicly available because they comprise de-identified electronic health records linked to Hospital Episode Statistics (HES) data and are subject to data access and information governance restrictions. Researchers may apply for data access through the Clinical Record Interactive Search (CRIS) oversight process at South London and Maudsley NHS Foundation Trust, subject to relevant approvals and information governance requirements.

## Acknowledgements

Interpretation of this work was informed by lived-experience perspectives from the study’s patient and public involvement groups, including people with intellectual disability and autistic adults without intellectual disability.

## Author Contribution

R.S., H.J., and K.W. conceived the study and formulated the research questions. K.W., H.J., and B.M. contributed to the analytical design. K.W., P.Y., and B.M. conducted the data analysis. K.W. and H.J. drafted the manuscript. All authors contributed to the interpretation of the results.

## Data availability

Data are not publicly available because they comprise de-identified electronic health records accessed under SLaM CRIS governance. Researchers may apply for access through the CRIS oversight process, subject to approval and relevant information-governance requirements.

