## Supplementary Material for "Impact of community Care (Education) and Treatment Reviews on secondary healthcare utilisation and costs among people with intellectual disability and autistic people: a matched cohort study"

**Supplementary Table S1. STROBE checklist for the retrospective matched cohort study**

|  | Item No | Recommendation | Page No |
| --- | --- | --- | --- |
| **Title and abstract** | 1 | (*a*) Indicate the study’s design with a commonly used term in the title or the abstract | 1, 5 |
|  |  | (*b*) Provide in the abstract an informative and balanced summary of what was done and what was found | 5 |
| Introduction | | | |
| Background/rationale | 2 | Explain the scientific background and rationale for the investigation being reported | 6 |
| Objectives | 3 | State specific objectives, including any prespecified hypotheses | 6 |
| Methods | | | |
| Study design | 4 | Present key elements of study design early in the paper | 6-7 |
| Setting | 5 | Describe the setting, locations, and relevant dates, including periods of recruitment, exposure, follow-up, and data collection | 6-8 |
| Participants | 6 | (*a*) Give the eligibility criteria, and the sources and methods of selection of participants | 6-9 |
|  |  | (b) For matched studies, give matching criteria and number of exposed and unexposed | 7, 9; Figure 1 |
| Variables | 7 | Clearly define all outcomes, exposures, predictors, potential confounders, and effect modifiers. Give diagnostic criteria, if applicable | 7-8 |
| Data sources/ measurement | 8 | For each variable of interest, give sources of data and details of methods of assessment (measurement). Describe comparability of assessment methods if there is more than one group | 6-8; Supplementary Table S2 |
| Bias | 9 | Describe any efforts to address potential sources of bias | 7-9 |
| Study size | 10 | Explain how the study size was arrived at | 7, 9; Figure 1 |
| Quantitative variables | 11 | Explain how quantitative variables were handled in the analyses. If applicable, describe which groupings were chosen and why | 8-9 |
| Statistical methods | 12 | (*a*) Describe all statistical methods, including those used to control for confounding | 8-9 |
|  |  | (*b*) Describe any methods used to examine subgroups and interactions | 9, 11; Table 5 |
|  |  | (*c*) Explain how missing data were addressed | 8-9 |
|  |  | (*d*) If applicable, describe analytical methods taking account of sampling strategy | 7, 9, 12 |
|  |  | (*e*) Describe any sensitivity analyses | 9-10; Supplementary Table S4 |
| Results | | | |
| Participants | 13 | (a) Report numbers of individuals at each stage of study, e.g., numbers potentially eligible, examined for eligibility, confirmed eligible, included in the study, completing follow-up, and analysed | 9-10; Figure 1 |
|  |  | (b) Give reasons for non-participation at each stage | 7; Figure 1 |
|  |  | (c) Consider use of a flow diagram | Figure 1 |
| Descriptive data | 14 | (a) Give characteristics of study participants (e.g. demographic, clinical, social) and information on exposures and potential confounders | 9; Table 1; Supplementary Table S2 |
|  |  | (b) Indicate number of participants with missing data for each variable of interest | Supplementary Table S2 |
| Outcome data | 15 | Report numbers of outcome events or summary measures | 10-11; Tables 2-5 |
| Main results | 16 | (*a*) Give unadjusted estimates and, if applicable, confounder-adjusted estimates and their precision (e.g., 95% confidence interval). Make clear which confounders were adjusted for and why they were included | 8-10; Tables 2-3 |
|  |  | (*b*) Report category boundaries when continuous variables were categorised | N/A |
|  |  | (*c*) If relevant, consider translating estimates of relative risk into absolute risk for a meaningful time period | N/A |
| Other analyses | 17 | Report other analyses done, e.g. analyses of subgroups and interactions, and sensitivity analyses | 10-11; Tables 4-5; Supplementary Table S3 |
| Discussion | | | |
| Key results | 18 | Summarise key results with reference to study objectives | 11 |
| Limitations | 19 | Discuss limitations of the study, taking into account sources of potential bias or imprecision. Discuss both direction and magnitude of any potential bias | 12 |
| Interpretation | 20 | Give a cautious overall interpretation of results considering objectives, limitations, multiplicity of analyses, results from similar studies, and other relevant evidence | 11-13 |
| Generalisability | 21 | Discuss the generalisability (external validity) of the study results | 12 |
| Other information | | | |
| Funding | 22 | Give the source of funding and the role of the funders for the present study and, if applicable, for the original study on which the present article is based | 13 |

**Supplementary Table S2. Unit costs applied to SLaM psychiatric inpatient and community mental health service activity**

**A. Psychiatric inpatient services**

| **SLaM service category** | **National Cost Collection category/code** | **Unit cost (£ per inpatient day, 2023/24 prices)** |
| --- | --- | --- |
| Adult mainstream acute | 10MHPS - Acute Adult Mental Health Care | £574.97 |
| PICU adult mainstream | 12MHPS - Adult Psychiatric Intensive Care Unit | £610.67 |
| Adult mainstream eating disorders | 13MHPS - Adult Eating Disorders | £839.28 |
| Adult mainstream perinatal | 14MHPS - Mother and baby | £1,171.44 |
| Adult mainstream locked rehabilitation | 17MHPS - Adult High dependency rehabilitation | £459.82 |
| Forensic mainstream - low secure unit (LSU) | 19MHPS - Adult Low Secure | £667.40 |
| Forensic mainstream - medium secure unit (MSU) | 20MHPS - Adult Medium Secure | £785.85 |
| Adult mainstream neuropsychiatry | 22MHPS - Adult Neuro-psychiatry / Acquired Brain Injury | £132.38 |
| CAMHS mainstream | 24MHPS - General child and young PERSON admitted PATIENT - Young PERSON (including High Dependency) | £1,499.10 |
| CAMHS eating disorder unit | 25MHPS - Eating Disorders admitted patient - Young person (13 years and over) | £1,446.27 |
| CAMHS - national and specialist | 30MHPS - Child and Young Person Learning Disabilities / Autism admitted patient | £2,088.83 |
| Adult mainstream continuing care | 35MHPS - Adult Admitted Patient Continuing Care | £544.72 |
| Adult mainstream rehabilitation | 36MHPS - Adult community rehabilitation unit | £399.37 |

**B. Community mental health services**

| **SLaM service category** | **National Cost Collection category/code** | **Unit cost (£ per contact, 2023/24 prices)** |
| --- | --- | --- |
| Home Treatment Service | MHCC A02 | £338.34 |
| General Psychiatry Service | MHCC A10 | £289.38 |
| Psychotherapy Service | MHCC A12 | £344.62 |
| Forensic Mental Health Service | MHCC B01 | £500.33 |
| Paediatric Liaison Service | MHCC C05 | £386.71 |
| Acquired Brain Injury Service | MHCC C08 | £309.33 |
| Community Team for Learning Disabilities | MHCC E01 | £370.91 |

Abbreviation: SLaM, South London and Maudsley NHS Foundation Trust; NCC, National Cost Collection; MHPS, Mental Health Provider Spells; MHCC, Mental Health Care Contacts; PICU, psychiatric intensive care unit; CAMHS, child and adolescent mental health services; LSU, low secure unit; MSU, medium secure unit.

Notes: Psychiatric inpatient activity was mapped to the corresponding MHPS service category and costed using the relevant unit cost per inpatient day. Community mental health activity was mapped to the corresponding MHCC service category and costed using the relevant unit cost per contact. For Home Treatment Service activity, the per-contact price is the daily price; the unit cost was applied according to the number of days of HTT service used in the analysis.

**Supplementary Table S3. Covariate balance before and after ATT-IPTW**

| **Covariate** | **C(E)TR before** | **Control before** | **SMD before** | **C(E)TR after** | **Control after** | **SMD after** |
| --- | --- | --- | --- | --- | --- | --- |
| Age | 23.3 | 25.4 | -0.164 | 23.3 | 23.6 | -0.022 |
| Sex (female) | 43.0% | 41.5% | 0.030 | 43.0% | 39.9% | 0.062 |
| Ethnicity |  |  |  |  |  |  |
| White | 50.1% | 43.9% | 0.124 | 50.1% | 51.3% | -0.025 |
| Black | 31.4% | 33.6% | -0.045 | 31.4% | 30.9% | 0.012 |
| Mixed | 9.1% | 8.6% | 0.020 | 9.1% | 8.2% | 0.032 |
| Asian | 5.9% | 6.4% | -0.022 | 5.9% | 5.9% | 0.000 |
| Other | 1.0% | 2.8% | -0.131 | 1.0% | 1.0% | 0.001 |
| Unknown | 2.4% | 4.8% | -0.126 | 2.4% | 2.7% | -0.014 |
| Deprivation score | 24.9 | 26.1 | -0.097 | 24.9 | 25.1 | -0.018 |
| Psychiatric Illness (%) |  |  |  |  |  |  |
| Substance use | 2.2% | 7.1% | -0.231 | 2.2% | 2.2% | 0.000 |
| Schizophrenia | 20.9% | 27.7% | -0.160 | 20.9% | 21.5% | -0.014 |
| Mood disorders | 14.4% | 11.7% | 0.081 | 14.4% | 12.0% | 0.071 |
| Anxiety disorders | 28.0% | 18.8% | 0.220 | 28.0% | 28.2% | -0.005 |
| Eating/sleep disorder | 2.8% | 1.6% | 0.081 | 2.8% | 2.6% | 0.019 |
| Personality | 8.1% | 5.8% | 0.089 | 8.1% | 7.9% | 0.007 |
| ADHD | 27.8% | 27.3% | 0.011 | 27.8% | 26.0% | 0.041 |
| Medication (%) |  |  |  |  |  |  |
| Antipsychotics | 91.1% | 58.8% | 0.802 | 91.1% | 91.0% | 0.002 |
| Antidepressants | 78.5% | 56.0% | 0.494 | 78.5% | 78.5% | -0.001 |
| Mood stabilisers | 49.7% | 31.2% | 0.384 | 49.7% | 48.9% | 0.017 |
| ADHD medication | 36.7% | 24.4% | 0.269 | 36.7% | 36.7% | 0.001 |
| Hypnotics | 86.0% | 65.3% | 0.497 | 86.0% | 86.3% | -0.008 |

The propensity sample contained all 493 C(E)TR and 1,216 control observations. Absolute SMDs below 0.10 were treated as indicative of acceptable balance. All included covariates were below 0.10 after weighting; the maximum absolute weighted SMD was 0.071. SMD, standardised mean difference.

**Supplementary Table S4. Sensitivity analyses for total secondary healthcare costs**

| **Analysis** | **Observations (n)** | **DID (£)** | **95% CI** |
| --- | --- | --- | --- |
| Primary ATT-IPTW PPML | 1,709 | -2,015 | -6,761 to 2,880 |
| Complete HES follow-up samples (index date before 1st Oct 2023) | 1,608 | -2,921 | -7,502 to 1,844 |
| Complete-case ethnicity | 1,639 | -1,924 | -6,626 to 2,509 |
| Covariate-adjusted weighted PPML | 1,709 | -2,090 | -6,712 to 2,643 |
| Weights truncated at 1st/99th percentiles | 1,709 | -2,108 | -6,876 to 2,838 |

IPTW, inverse probability of treatment weighting; ATT, average treatment effect on the treated; PPML, Poisson pseudo-maximum likelihood model. Propensity scores and ATT weights were re-estimated within each replicate; truncation thresholds were also recalculated within each replicate.

**Supplementary Fig S1. Standardised Mean Differences before and after weighting.**

Love plot showing standardised mean differences (SMDs) for baseline covariates between the community C(E)TR and control groups before and after ATT weighting. Values closer to zero indicate improved covariate balance. Substantial baseline imbalance was observed before weighting, particularly for psychotropic medication variables, while all post-weighting absolute SMDs were below 0.10.

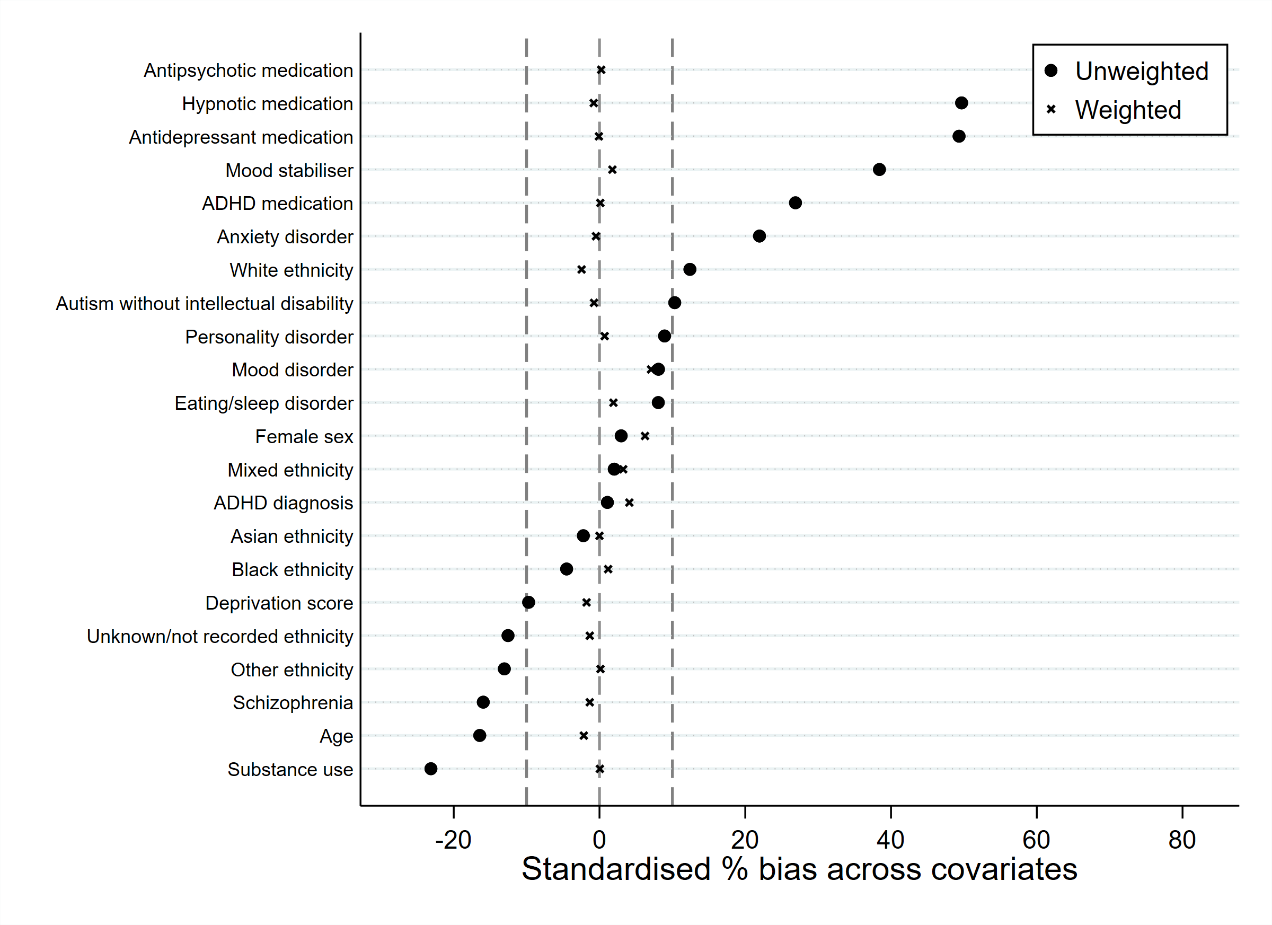

**Supplementary Fig S2. Propensity-score overlap in the full primary sample**

Exposure-specific propensity-score distributions show usable but incomplete overlap, with a small number of C(E)TR observations receiving low estimated propensity scores.

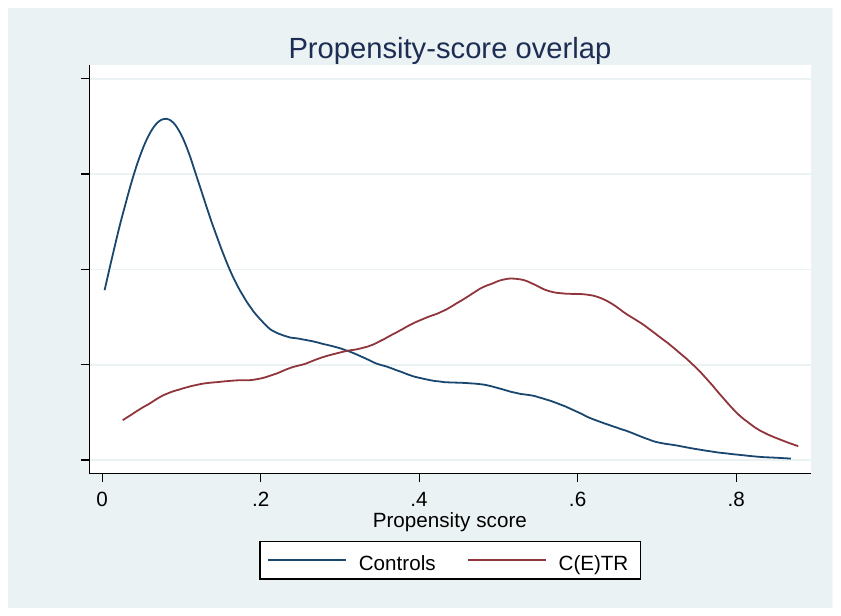

**Supplementary Fig S3. Distribution of ATT-IPTW weights**

Treated observations were assigned weight 1 by definition; control observations' weights were right-skewed. The 99th percentile was 2.239, and the maximum was 6.646.

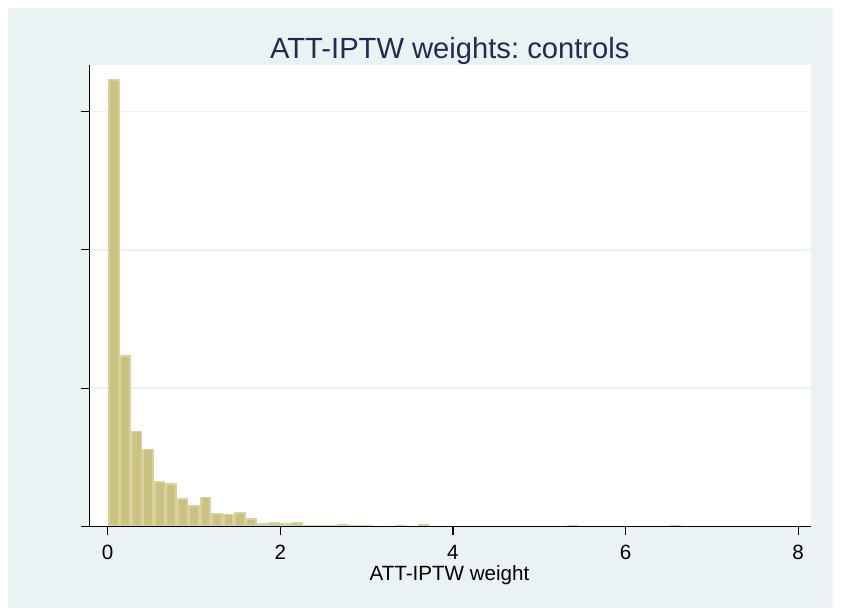
